# Learned or fixed distance metrics for patient retrieval in ICU prediction models: a pre-registered factorial study reconciling discordant findings

**DOI:** 10.64898/2026.12.21.26368375

**Authors:** Rosalía Cayuela, Clara Brunet Villarejo, Petter Axcell Peñafiel Macías, Ramsés Marrero García

**Affiliations:** AI Laboratory, Digital Transformation and Artificial Intelligence Program, Hospital Clínic de Barcelona, Barcelona, Spain; Universitat de Barcelona, Barcelona, Spain

**Keywords:** nearest neighbours, metric learning, neighbourhood components analysis, intensive care, transportability, retrieval augmentation, dataset shift

## Abstract

**Background:** Retrieving similar patients from a destination hospital is one way to adapt intensive care unit (ICU) prediction models. Two studies reached opposite conclusions about the distance used for retrieval. PRAM found a fixed cosine distance better than a learned neighbourhood components analysis (NCA) metric; PERISIM found a learned diagonal NCA metric better than cosine. We aimed to identify which differences between the two pipelines explain the discordance.

**Methods:** Pre-registered factorial study (OSF 10.17605/OSF.IO/3SBFG). Four factors had a PERISIM and a PRAM level: use of the neighbours (standalone k-nearest-neighbour prediction or a mixture with a frozen model), vote (smoothed count or inverse distance), NCA implementation (diagonal or full matrix) and setting. Tier 1 crossed the first three factors in PERISIM’s setting: four ICU databases, six destination units, hypotension within 6 h. Tier 2 rebuilt PRAM’s setting (MIMIC-IV to eICU-CRD; acute kidney injury and 168-h mortality) and crossed the same factors. The estimand was the difference in AUROC between the NCA arm and the cosine arm, with bootstrap 95 % confidence intervals and a pre-specified attribution rule. Euclidean, mutual-information and locally fitted metrics, and cosine computed on the learned embedding, were secondary comparators.

**Results:** With PERISIM’s pipeline, NCA had a higher AUROC than cosine in all six Tier 1 units (+0.0067 to +0.0190) and a lower log-loss. With PRAM’s pipeline in its rebuilt setting, cosine had a higher AUROC than NCA for acute kidney injury (−0.0018, 95 % CI −0.0033 to −0.0003) and mortality (−0.0041, −0.0057 to −0.0024). No single factor reversed the ordering in both tiers. Switching use and implementation together to PRAM’s levels removed the NCA advantage in five of six Tier 1 units. Switching both to PERISIM’s levels in Tier 2 gave NCA an advantage for acute kidney injury (+0.0343, +0.0303 to +0.0383) and no difference for mortality (−0.0025, −0.0069 to +0.0019). The vote changed the difference by at most 0.0007. Cosine computed on the learned embedding came within 0.0044 AUROC of NCA in every Tier 1 unit.

**Conclusions:** The discordance between the two studies is mainly methodological. A learned diagonal metric helps when the nearest neighbours carry the prediction; when they correct a frozen model, metric choice matters little and cosine is a reasonable default. The two findings are complementary.

## Introduction

A prediction model developed in one ICU usually loses accuracy in another. One way to adapt it without refitting is to retrieve, for each new patient, the most similar patients already seen in the destination hospital and use their outcomes. How similarity is measured is then a central design choice: a fixed distance, such as cosine or a weighted Euclidean distance, or a metric learned from labelled data, such as neighbourhood components analysis (NCA; Goldberger et al., 2004).

PRAM (Jeong et al., 2026) mixes the prediction of a frozen model with the outcome rate of the k nearest patients in a bank from the destination hospital. Its authors list how to define similar patients, how many to retrieve and how to mix them as open questions. In its supplementary Table S13 (MIMIC-IV to eICU-CRD), cosine distance gave a larger gain over the frozen logistic model than an NCA metric, whether the metric was transferred from development or fitted on the target bank: for acute kidney injury, +0.0197 AUROC for cosine against +0.0105 and +0.0131 for NCA; for 168-h mortality, +0.0358 against +0.0268 and +0.0262.

PERISIM, a line of work on k-nearest-neighbour (kNN) prediction in which a diagonal NCA metric is learned in some ICU databases and used, frozen, with the patients of another, compared its learned metric with fixed distances on the same case base and reached the opposite conclusion. Its setting differs from PRAM’s in several ways at once: the neighbours make the prediction instead of correcting a frozen model, the vote counts distinct patients instead of weighting by inverse distance, the NCA is restricted to a diagonal weighting of variables, and the data are time-varying landmarks with a different outcome.

When two studies reach different conclusions about the same design choice and differ in several factors at once, neither result alone says which factor matters. We designed a pre-registered factorial study that rebuilds both pipelines and crosses their differences, to identify which of them explain the discordance about learned against fixed metrics.

## Methods

### Study design and registration

The factorial study was pre-registered on OSF (10.17605/OSF.IO/3SBFG) before any of its analyses were run; the plan, estimand, hypotheses and attribution rule below are those of the registration. Deviations were dated before the runs they affected. The comparison of the learned metric with cosine in PERISIM’s setting, which motivated the study, was specified and committed before it was run but after earlier PERISIM results were known; it is reported as pre-specified post hoc, together with its secondary comparators. Reporting follows TRIPOD+AI (Collins et al., 2024); the completed checklist is Supplementary Table S1.

### Data sources

INSPIRE (Lim et al., 2024), MIMIC-IV (Johnson et al., 2023), eICU-CRD (Pollard et al., 2018) and NWICU (Moukheiber et al., 2024) are de-identified, credentialed databases distributed by PhysioNet (Goldberger et al., 2000). Only aggregate results are reported, with no cell describing fewer than 10 patients.

### PERISIM’s setting (Tier 1)

#### Cohort and outcome

Adults in their first post-operative ICU stay of the hospitalisation. A landmark L was taken every 2 h from 2 to 48 h after ICU admission when the patient was normotensive and observable. Inputs summarised the previous 6 h of mean arterial pressure (MAP) and heart rate; the last oxygen saturation, respiratory rate and temperature; haemoglobin, creatinine and lactate (72-h look-back); current and recent vasopressor, sedation and ventilation; age, sex, body mass index, emergency status and surgical group. The outcome was hypotension within 6 h: an hourly median MAP below 65 mmHg in [L, L + 6 h).

#### Units

In a rotation, each of INSPIRE, MIMIC-IV and eICU-CRD was in turn the destination and the other two were the development sites. The three frozen metrics were then applied to NWICU (pre-registered, OSF 10.17605/OSF.IO/P5CA3). This gives six destination units. Within a destination, patients were split in five folds; the training folds formed the case base (the bank) and every landmark of the test fold was scored.

#### The learned diagonal metric (kNN-NCA)

Each input x_j is mapped to a consensus shape function g_j, its accumulated local effect (ALE) on the log-odds (Apley & Zhu, 2020), averaged over M = 40 models fitted on the development sites with the site as a nuisance column:

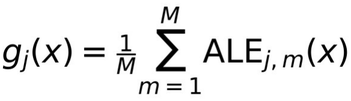

The distance between landmarks a and b is a weighted Euclidean distance in that space, with one positive weight per variable:

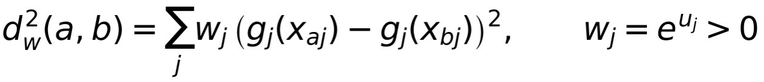

The weights maximise the leave-one-patient-out probability that a landmark’s soft neighbours share its label. For an anchor i with candidate set C_i (its 500 nearest landmarks from its own site, excluding its own patient), with label smoothing η = 10⁻³ towards the prevalence π of its label:

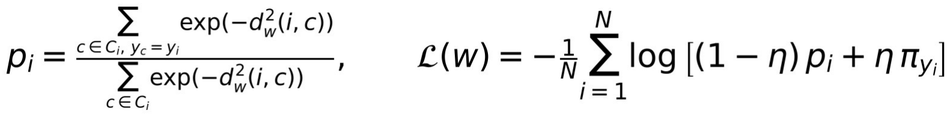

#### PERISIM’s vote

A query retrieves its k = 50 nearest neighbours in the destination’s bank, each other patient entering once (at its closest landmark) and the query’s own patient never. With n₁ of the k neighbours having the outcome, π the bank’s prevalence and α chosen by leave-one-patient-out log-loss on the bank:

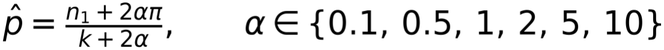

#### Secondary comparators (Tier 1)

On the same bank, k and vote, the transported NCA was also compared with: a Euclidean distance and a mutual-information-weighted distance on the same neutral axes as cosine (weights from the development sites); the same diagonal NCA refitted on the destination’s training folds (NCA, local); and cosine computed in the learned space, that is on the shape functions scaled by √w_j and centred on the bank (cosine on the NCA embedding). The last comparator keeps the learned weights and changes only the distance function.

#### Missing data

In Tier 1 a missing input was its own value (a missing indicator), so no landmark was excluded for missingness.

##### PRAM’s setting rebuilt (Tier 2)

PRAM’s code was not available; we rebuilt its setting from its preprint and supplementary tables. Cohort: adults in their first ICU stay of at least 24 h, MIMIC-IV v3.1 restricted to anchor years 2008–2019 (development) and eICU-CRD v2.0 (target), excluding stays with no serum creatinine in the first 24 h. Features: PRAM’s 42, namely age, sex, baseline creatinine (first-24-h minimum) and the minimum, maximum and last first-24-h value of 13 vital signs and laboratory variables, with plausibility ranges. Outcomes: acute kidney injury within 168 h after the 24-h anchor (creatinine ≥ baseline + 0.3 mg/dL or ≥ 1.5 × baseline) and in-hospital death within 168 h. Pipeline: preprocessing (imputation by chained equations, van Buuren & Groothuis-Oudshoorn, 2011, and standardisation) fitted on the MIMIC-IV training split (56 %); a frozen L2 logistic regression per outcome (CatBoost, Prokhorenkova et al., 2018, as secondary); in eICU-CRD, five stratified folds, the bank being the other four folds, k = 50.

##### Factors

Four factors, each with a PERISIM level and a PRAM level:

| Factor | PERISIM level | PRAM level |
|---|---|---|
| U, use of the neighbours | standalone kNN prediction | mixture with the frozen model, p = (1 − a)·p_base + a·p_kNN |
| V, vote | smoothed count over distinct patients | inverse distance, weight 1/(d + 10<sup>-6</sup>) |
| I, NCA implementation | diagonal NCA | scikit-learn full-matrix NCA (Pedregosa et al., 2011) |
| S, setting | landmarks, hypotension, four databases | 42 first-24-h features, acute kidney injury and 168-h mortality |

In the mixtures, a was chosen from 0.00 to 0.50 in steps of 0.05 by three-fold cross-validation inside the bank, maximising the AUROC of the pooled inner predictions (ties to the smaller a). The frozen base model was a logistic regression in both tiers (Tier 1: the transported logistic comparator of each rotation; LightGBM, Ke et al., 2017, as secondary). The full-matrix NCA was fitted on 5,000 development patients (Tier 1, on the frozen metric’s unweighted embedding) or stays (Tier 2). Cosine was computed on standardised inputs centred on the bank. Tier 1 crossed U, V and I in PERISIM’s data; Tier 2 crossed the same factors in PRAM’s rebuilt setting; S was read by comparing the tiers at matched levels.

##### Estimand, hypotheses and attribution rule

In every cell, the estimand was the difference in AUROC between the NCA arm and the cosine arm with the same use and vote, and the effect of a factor was the change in that difference when the factor moved from one level to the other:

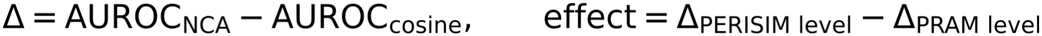

The other factors stayed at each tier’s home levels (Tier 1: standalone, PERISIM’s vote, diagonal NCA; Tier 2: mixture, inverse-distance vote, full-matrix NCA transferred). A cell’s verdict was “NCA better” when the lower 95 % limit of Δ was above 0, “cosine better” when the upper limit was below 0, and “no difference shown” otherwise.

Four hypotheses were registered: H-U, the NCA advantage is larger standalone than mixed; H-V, the vote matters; H-I, the diagonal NCA does better than the full-matrix NCA; H-S, in PRAM’s setting at PERISIM’s levels no NCA advantage is shown. Each was supported if its effect’s lower 95 % limit was above 0 in every unit it names, not supported if an upper limit was below 0, and inconclusive otherwise. Before the attribution, Tier 2 had to reproduce the direction of PRAM’s Table S13 at PRAM’s levels (R0).

#### Attribution rule

A factor was sufficient to reverse the ordering in a tier if switching it alone from the home levels changed the verdict on Δ from one non-null category to the other or to “no difference shown”. The main explanation was the factor sufficient in both tiers in opposite directions; if none was, pairs of factors were examined the same way.

##### Sensitivity analyses

Pre-specified: the full-matrix NCA fitted on 2,000 and 10,000 development stays, and fitted on the target bank; the secondary base models. Added as dated deviations: an acute kidney injury outcome with the 48-h window of the KDIGO guideline for the 0.3 mg/dL rise (KDIGO Acute Kidney Injury Work Group, 2012), and the mixing weight a chosen by log-loss instead of AUROC.

##### Statistical analysis

Confidence intervals came from 2,000 bootstrap resamples of patients (Tier 1) or stays (Tier 2), shared by all arms of a unit and outcome; they reflect test-set sampling, not refitting variance. Secondary measures were log-loss, calibration in the large (CITL) and calibration slope (Van Calster et al., 2016), and the chosen mixing weights. No sample size was calculated: every eligible patient in each database was used, and precision is reported through the confidence intervals. Integrity gates required the rebuilt Tier 1 comparators to reproduce the stored predictions to 10⁻⁹, and the Tier 2 cohort and features to be checked before any outcome was joined to a model. Analyses used Python with scikit-learn, PyTorch and FAISS.

## Results

### Learned metric against cosine in PERISIM’s setting

With PERISIM’s pipeline (standalone kNN, PERISIM’s vote, transported diagonal NCA), the learned metric had a higher AUROC and a lower log-loss than cosine in all six units (Table 1). The Tier 1 home cell of the factorial study reproduced these values to the fourth decimal, and all 22 Tier 1 integrity gates reproduced the stored predictions (maximum absolute difference 2.2 × 10⁻¹⁶).

**Table 1.** Transported diagonal NCA against cosine on the same bank, k and vote. Positive values favour the learned metric. 95 % CIs from 2,000 patient resamples.

| Destination ← development sites | Δ AUROC, NCA − cosine (95 % CI) | Δ log-loss, cosine − NCA (95 % CI) |
|---|---|---|
| INSPIRE ← MIMIC-IV + eICU-CRD | +0.0177 (+0.0145 to +0.0209) | +0.0128 (+0.0112 to +0.0144) |
| MIMIC-IV ← INSPIRE + eICU-CRD | +0.0067 (+0.0056 to +0.0079) | +0.0077 (+0.0067 to +0.0088) |
| eICU-CRD ← INSPIRE + MIMIC-IV | +0.0159 (+0.0147 to +0.0171) | +0.0146 (+0.0138 to +0.0155) |
| NWICU ← MIMIC-IV + eICU-CRD | +0.0171 (+0.0093 to +0.0251) | +0.0100 (+0.0066 to +0.0137) |
| NWICU ← INSPIRE + eICU-CRD | +0.0179 (+0.0102 to +0.0256) | +0.0106 (+0.0069 to +0.0144) |
| NWICU ← INSPIRE + MIMIC-IV | +0.0190 (+0.0116 to +0.0270) | +0.0113 (+0.0079 to +0.0151) |

### Secondary comparators in PERISIM’s setting

Table 2 gives every metric on the same bank, k and vote. Cosine computed on the NCA embedding differed from the transported NCA by +0.0004 (−0.0010 to +0.0018) AUROC in INSPIRE, +0.0001 (−0.0003 to +0.0006) in MIMIC-IV and −0.0006 (−0.0011 to −0.0001) in eICU-CRD. In the three NWICU units the differences ranged from −0.0044 to −0.0018, with two of three intervals below 0. Its log-loss was higher than the NCA’s by 0.0000 to 0.0045.

**Table 2.** Every metric in PERISIM’s setting (standalone kNN, k = 50, PERISIM’s vote). For NWICU, the transported metrics are named by their development sites. CITL: calibration in the large.

| Destination | Metric | AUROC | Log-loss | CITL | Slope |
|---|---|---|---|---|---|
| INSPIRE | NCA, transported | 0.7788 | 0.3276 | +0.023 | 1.019 |
| INSPIRE | NCA, local | 0.7818 | 0.3265 | +0.033 | 1.064 |
| INSPIRE | Cosine on the NCA embedding | 0.7792 | 0.3292 | −0.120 | 1.080 |
| INSPIRE | Mutual-information-weighted | 0.7696 | 0.3324 | +0.021 | 1.061 |
| INSPIRE | Euclidean | 0.7647 | 0.3381 | +0.062 | 1.187 |
| INSPIRE | Cosine | 0.7611 | 0.3404 | −0.115 | 1.122 |
| MIMIC-IV | NCA, transported | 0.7806 | 0.5059 | +0.021 | 1.011 |
| MIMIC-IV | NCA, local | 0.7836 | 0.5031 | −0.002 | 1.012 |
| MIMIC-IV | Cosine on the NCA embedding | 0.7807 | 0.5059 | −0.049 | 1.011 |
| MIMIC-IV | Mutual-information-weighted | 0.7815 | 0.5051 | +0.012 | 1.005 |
| MIMIC-IV | Euclidean | 0.7734 | 0.5138 | −0.022 | 1.112 |
| MIMIC-IV | Cosine | 0.7739 | 0.5136 | −0.104 | 1.065 |
| eICU-CRD | NCA, transported | 0.7992 | 0.3965 | +0.008 | 1.025 |
| eICU-CRD | NCA, local | 0.7998 | 0.3960 | +0.008 | 1.046 |
| eICU-CRD | Cosine on the NCA embedding | 0.7987 | 0.3981 | −0.110 | 0.995 |
| eICU-CRD | Mutual-information-weighted | 0.7941 | 0.4005 | −0.006 | 1.065 |
| eICU-CRD | Euclidean | 0.7845 | 0.4100 | −0.003 | 1.171 |
| eICU-CRD | Cosine | 0.7833 | 0.4112 | −0.112 | 1.124 |
| NWICU | NCA, transported (INSPIRE + MIMIC-IV) | 0.7927 | 0.3180 | +0.072 | 1.045 |
| NWICU | NCA, transported (INSPIRE + eICU-CRD) | 0.7916 | 0.3188 | +0.087 | 1.001 |
| NWICU | NCA, transported (MIMIC-IV + eICU-CRD) | 0.7908 | 0.3193 | +0.102 | 1.062 |
| NWICU | Cosine on the NCA embedding (MIMIC-IV + eICU-CRD) | 0.7890 | 0.3213 | −0.106 | 0.996 |
| NWICU | Cosine on the NCA embedding (INSPIRE + MIMIC-IV) | 0.7883 | 0.3225 | −0.138 | 1.098 |
| NWICU | Cosine on the NCA embedding (INSPIRE + eICU-CRD) | 0.7873 | 0.3217 | −0.102 | 0.962 |
| NWICU | NCA, local | 0.7857 | 0.3225 | +0.088 | 1.066 |
| NWICU | Euclidean | 0.7738 | 0.3295 | +0.108 | 1.120 |
| NWICU | Cosine | 0.7738 | 0.3293 | −0.076 | 1.137 |

The NCA refitted locally had an AUROC 0.0006 to 0.0030 higher than the transported NCA in INSPIRE, MIMIC-IV and eICU-CRD, and 0.0051 to 0.0070 lower in NWICU. The mutual-information-weighted metric had an AUROC 0.0076 to 0.0107 above cosine; it was below the NCA in INSPIRE and eICU-CRD and matched it in MIMIC-IV (0.7815 against 0.7806). Cosine and Euclidean distance on the same axes differed by at most 0.0036 AUROC.

The transported NCA had a calibration in the large of +0.008 to +0.102 and a calibration slope of 1.001 to 1.062. Cosine on the neutral axes had a calibration in the large of −0.115 to −0.076 and a slope of 1.065 to 1.137.

### PRAM’s setting rebuilt

The rebuilt cohort had 44,021 MIMIC-IV stays and 88,597 eICU-CRD stays (flow in Supplementary Table S2). Table 3 compares it with PRAM’s reported values. Two extraction errors (MIMIC-IV weight; eICU-CRD Glasgow Coma Scale components) were found in the pre-model check and corrected, and an outcome with KDIGO’s 48-h window was added as sensitivity; all three were dated deviations.

**Table 3.** Fidelity of the rebuilt setting to PRAM (eICU-CRD, descriptive).

| Quantity | AKI, ours | AKI, PRAM | Mortality, ours | Mortality, PRAM |
|---|---|---|---|---|
| Prevalence | 17.6 % | 6.1 % | 6.4 % | 4.6 % |
| Frozen logistic AUROC | 0.744 | 0.690 | 0.848 | 0.774 |
| Gain over frozen logistic, cosine mixture | +0.0224 | +0.0197 | +0.0115 | +0.0358 |
| Gain, mutual-information mixture | +0.0236 | +0.0216 | +0.0112 | +0.0367 |
| Gain, full-matrix NCA mixture (transferred) | +0.0206 | +0.0105 | +0.0075 | +0.0268 |
| Gain, full-matrix NCA mixture (target bank) | +0.0187 | +0.0131 | +0.0079 | +0.0262 |

#### R0

At PRAM’s levels (mixture with the frozen logistic model, inverse-distance vote, full-matrix NCA transferred), cosine had a higher AUROC than NCA for acute kidney injury (Δ = −0.0018, 95 % CI −0.0033 to −0.0003; PRAM −0.0092) and for mortality (−0.0041, −0.0057 to −0.0024; PRAM −0.0090). The direction of Table S13 was reproduced with confidence.

### Hypotheses

**Table 4.**
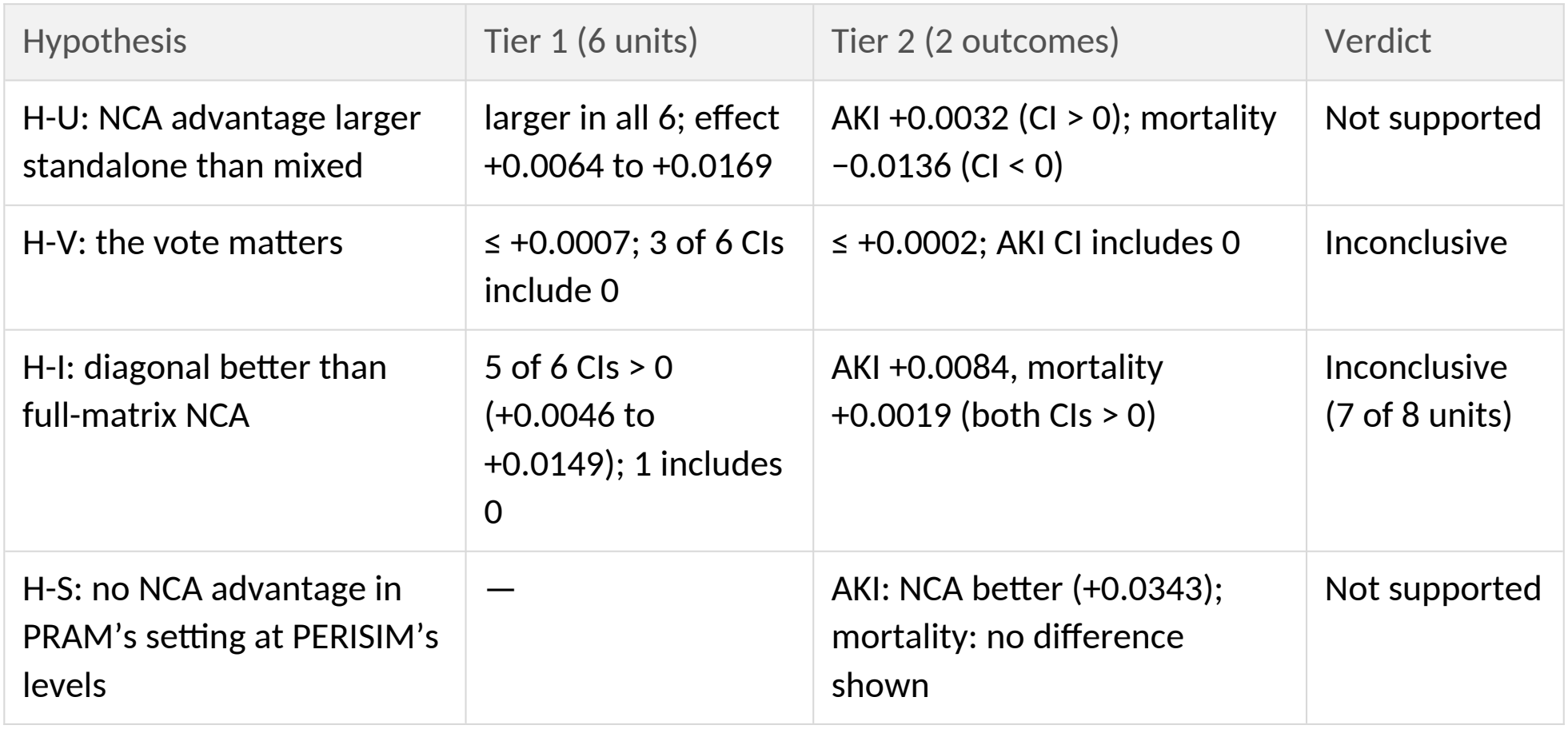
Pre-registered hypotheses and verdicts.

### Attribution

No single factor was sufficient to reverse the ordering in both tiers. In Tier 2, switching U alone or I alone to PERISIM’s level changed the verdict for acute kidney injury (U: +0.0014, −0.0015 to +0.0043; I: +0.0066, +0.0044 to +0.0087) but not for mortality. In Tier 1, switching U alone to PRAM’s level changed the verdict in 3 of 6 units, I alone in 1 of 6, and V in none.

Switching U and I together to PRAM’s levels changed the verdict in 5 of 6 Tier 1 units; in eICU-CRD, NCA kept an advantage (+0.0025, +0.0021 to +0.0029). Switching both to PERISIM’s levels in Tier 2 gave NCA an advantage for acute kidney injury (+0.0343, +0.0303 to +0.0383) and no difference for mortality (−0.0025, −0.0069 to +0.0019). Figure 1 shows Δ under the four combinations of use and implementation in every unit.

**Figure 1.**
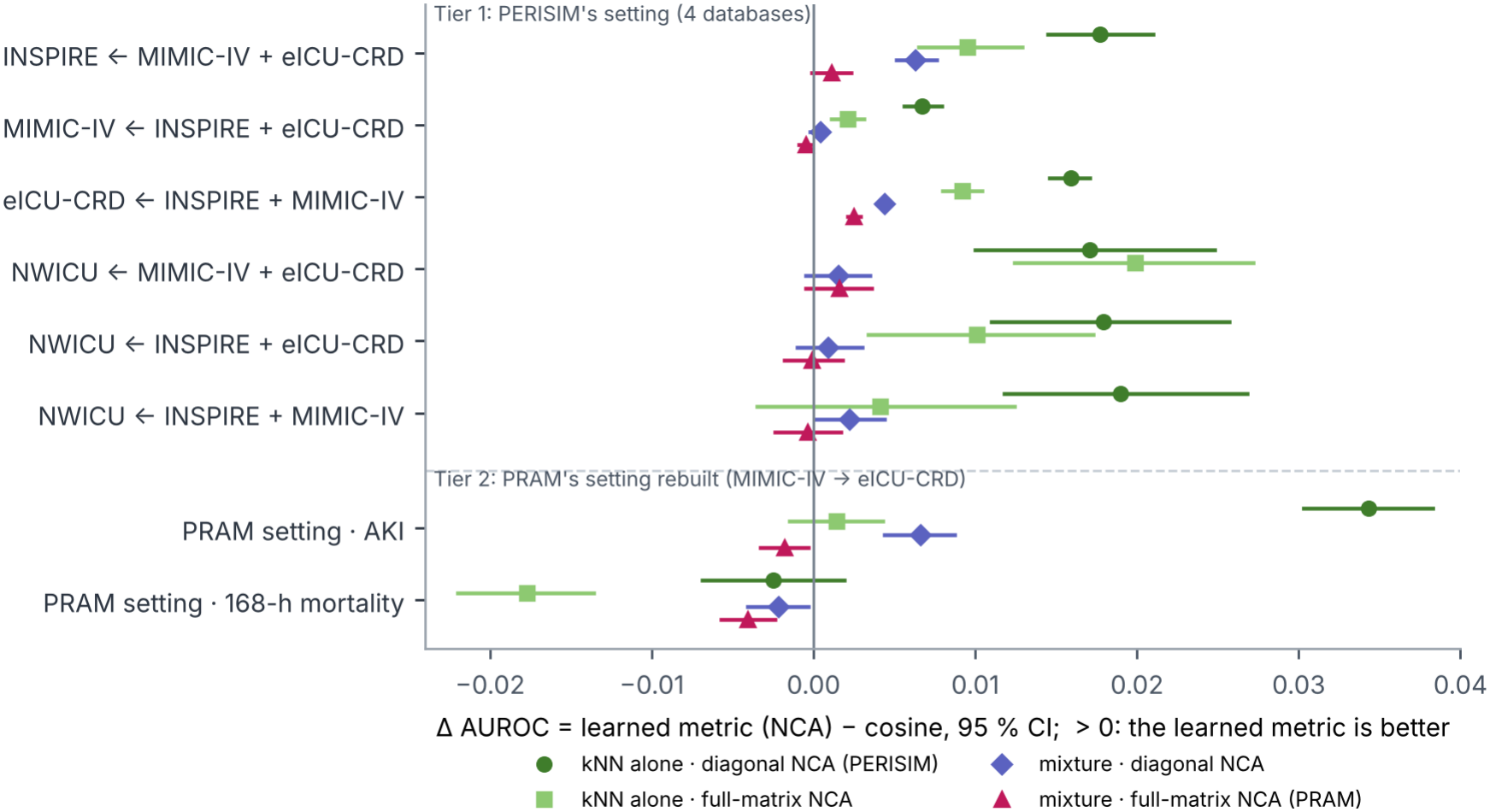
Δ AUROC (NCA − cosine, 95 % CI) under the four combinations of use (standalone kNN or mixture with the frozen model) and NCA implementation (diagonal or full matrix), with the vote at each tier’s home level. Green circles: PERISIM’s pipeline; magenta triangles: PRAM’s pipeline. Values above 0 favour the learned metric.

### Behaviour of the factors

- **Full-matrix NCA.** In Tier 2 it did not have a higher AUROC than cosine in any cell: standalone or mixed, fitted on 2,000, 5,000 or 10,000 stays, or on the target bank. Standalone, the diagonal NCA reached an AUROC of 0.763 for acute kidney injury and the full-matrix NCA 0.730.
- **Mixture.** Differences between metrics of 0.01–0.03 AUROC standalone were 0.000–0.006 in the mixtures, with a ≤ 0.5.
- **Mortality.** Standalone, the full-matrix NCA was below cosine (−0.0177, −0.0220 to −0.0136). The mutual-information metric did not differ from cosine in the mortality mixtures with the logistic base (−0.0001, −0.0016 to +0.0014), as in PRAM’s Table S13.
- **Correlation with the base model.** In Tier 2 (acute kidney injury, logistic base), the correlation between the kNN prediction and the base prediction was 0.56 for cosine, 0.61 for the full-matrix NCA and 0.82 for the diagonal NCA.
- **Calibration in Tier 2.** The frozen logistic model had a calibration in the large of −0.320 and a slope of 0.816 for acute kidney injury. For the same outcome, the mixtures with the logistic base had a calibration in the large of −0.122 to −0.054 and slopes of 1.08 to 1.35 (Supplementary Table S3).

### Sensitivity analyses

With KDIGO’s 48-h window (eICU-CRD prevalence 15.5 %), the home cell again favoured cosine (−0.0019, −0.0034 to −0.0003). Switching U and I to PERISIM’s levels gave NCA an advantage (+0.0387, +0.0343 to +0.0429), as with the primary outcome. With the mixing weight chosen by log-loss, the home cells were −0.0017 (−0.0031 to −0.0002) for acute kidney injury and −0.0037 (−0.0055 to −0.0019) for mortality, and the verdicts after switching U did not change. Every Tier 2 cell is in Supplementary Table S4.

## Discussion

### Principal findings

The two studies disagree about learned against fixed metrics mainly because of how they use the neighbours and how they learn the metric, not because either result is wrong. With PRAM’s pipeline, a mixture with a frozen model and a full-matrix NCA, the learned metric lost its advantage over cosine in PERISIM’s data too. With PERISIM’s pipeline, a standalone kNN with a diagonal NCA, the learned metric beat cosine in PRAM’s setting for acute kidney injury. The vote played no part, and the setting alone did not explain the reversal.

### Why the two results are complementary

The two pipelines answer different questions. PRAM asks how to improve a frozen model with neighbours from the destination hospital. There, the base model carries most of the signal and the kNN contributes a bounded correction (a ≤ 0.5): differences between metrics shrank from 0.01–0.03 to at most 0.006 AUROC. Under those conditions cosine is a sound, cheap default, as PRAM chose.

PERISIM asks whether a learned geometry of patient similarity can make the prediction by itself and be reused across hospitals. There, the metric decides which patients vote, and a constrained learned metric beat cosine in every unit, including a database that the metric never saw (NWICU). This answers, for one use, the first of the questions that PRAM’s authors left open, how to define similar patients: a learned diagonal weighting helps when the neighbours make the prediction and matters little when they correct a frozen model.

### Possible mechanisms

The learned weights, not the distance function, carry the advantage. Cosine computed in the learned space matched the NCA in INSPIRE, MIMIC-IV and eICU-CRD and came within 0.0044 AUROC of it in NWICU, while cosine on the unweighted axes stayed 0.0067 to 0.0190 below. What the diagonal NCA adds is a ranking of which variables should decide similarity.

The full-matrix NCA was the weakest metric in PRAM’s setting in every configuration, including larger fitting samples. A diagonal NCA estimates one weight per variable; a full matrix estimates a linear map with many more parameters, which may overfit the development data and transport less well. This is a hypothesis: our design did not separate the number of parameters from other differences between the two implementations.

The mixture can hide as well as shrink. For mortality, a standalone full-matrix NCA was clearly below cosine, but the mixture made the difference small. The diagonal NCA’s predictions were also more correlated with the frozen model’s (0.82 against 0.56 for cosine, acute kidney injury), which leaves less new information for a mixture to add; this may be why its standalone advantage did not carry into the mixtures.

The outcome mattered. For 168-h mortality, no metric gained from weighting variables in either study: in PRAM’s Table S13 and in our reconstruction, the mutual-information metric matched cosine. Whether a learned metric helps depends on whether some variables carry much more of the outcome than others.

### Transport and calibration

The transported metric did almost as well as one refitted in the destination, and better in NWICU. A metric learned in two databases can therefore be reused without destination labels for its fitting; the bank still needs local outcomes. The learned metric was also better calibrated than cosine, whose slope was further from 1 in every unit and whose calibration in the large was further from 0 in INSPIRE, MIMIC-IV and eICU-CRD, so the gain in log-loss is not only a gain in ranking.

### Implications

For retrieval used to correct a strong frozen model, the choice of distance is a minor decision and a fixed distance is adequate. For case-based prediction in which the neighbours are the model, a learned, constrained metric is worth its cost and can be transported. A combination remains untested: a learned diagonal metric as the retrieval space of a mixture in which the neighbours carry more of the prediction, for example with a weak base model or larger mixing weights.

### Strengths and limitations

The study was pre-registered, reproduced the direction of the published result before attributing it, and crossed the candidate factors in both settings instead of arguing from one. Its limits:

- PRAM’s code was not available to us. Tier 2 is a reconstruction from PRAM’s preprint and supplementary tables. It has about 30 % more stays than PRAM, a higher acute kidney injury prevalence in eICU-CRD (17.6 % against 6.1 %) and a stronger frozen logistic model (AUROC 0.744 against 0.690), and it reproduced S13 with a smaller effect. The outcome definition, the cohort filters and the NCA implementation are the likely sources of these differences. The attribution needed only the direction of S13, which was reproduced with confidence, and the verdicts held with KDIGO’s 48-h definition (prevalence 15.5 %) and with the mixing weight chosen by log-loss. That PRAM used scikit-learn’s full-matrix NCA is our assumption.
- The attribution rule turns confidence intervals into categories, so a switch can be “sufficient” by moving an interval just across 0. Intervals reflect test-set sampling only.
- Tier 1 re-used data whose standalone result was known; only the factors it added were new. The three NWICU units share the destination and are not independent.
- The setting factor bundles data representation, population and outcome; the design does not separate them. PERISIM’s setting has one outcome.
- The secondary comparators were pre-specified post hoc and are descriptive; the study was not powered for them. Performance was not compared across patient subgroups, so the study says nothing about fairness.

## Conclusion

A learned patient-similarity metric beats cosine when the nearest neighbours make the prediction and the metric is a diagonal weighting of variables; it adds little when the neighbours correct a strong frozen model, where cosine is a reasonable default. PRAM’s finding and PERISIM’s are both valid within their pipelines and together describe when learning the metric is worth it.

## Data Availability

The databases are available from PhysioNet to credentialed users and are not redistributed.
Aggregate results behind every number are in the code repository https://github.com/ramsestein/perisim_knn_nca (MIT licence):

https://physionet.org/content/inspire/1.4.2/

https://physionet.org/content/mimiciv/3.1/

https://physionet.org/content/eicu-crd/2.0/

https://physionet.org/content/nwicu-northwestern-icu/0.1.0/

## Declarations

### Context of this work

These analyses are part of the PERISIM research line (AI Laboratory, Hospital Clínic de Barcelona). They are reported here because they answer a specific question about learned and fixed metrics and are not part of the main PERISIM study.

### Ethics

This is a secondary analysis of de-identified databases distributed by PhysioNet under credentialed access and data use agreements. The PERISIM research line, of which this study is part, received a favourable opinion from the Research Ethics Committee (CEIm) of Hospital Clínic de Barcelona on 17 December 2026 (reference HCB/2026/1429; protocol version 1.1). The opinion covers the whole research line and was issued after the analyses reported here had been run. Each database was created with the approval of the review boards of its source institutions, which waived individual informed consent: INSPIRE, Institutional Review Board of Seoul National University Hospital (H-2210-078-1368; Lim et al., 2024); MIMIC-IV, Institutional Review Board of Beth Israel Deaconess Medical Center (Johnson et al., 2023); eICU-CRD, exempt from institutional review board approval owing to its retrospective design, the absence of patient intervention and a de-identification certified as meeting HIPAA safe-harbor standards (Pollard et al., 2018); NWICU, Northwestern University Institutional Review Board (Moukheiber et al., 2024). No patient-level data were shared or redistributed; only aggregate results, with no cell describing fewer than 10 patients, are reported.

### Pre-registration

OSF 10.17605/OSF.IO/3SBFG (factorial study) and 10.17605/OSF.IO/P5CA3 (NWICU transport). Deviations are dated in the project’s decision log.

### Patient and public involvement

None.

### Data availability

The databases are available from PhysioNet to credentialed users and are not redistributed. Aggregate results behind every number are in the code repository.

### Code availability

https://github.com/ramsestein/perisim_knn_nca (MIT licence): the diagonal NCA, the cosine comparison and its secondary comparators, the rebuilt PRAM setting, both tiers of the factorial study and their tests.

### Use of generative AI

Claude (Anthropic) was used to help write analysis code and tests and to draft and edit the manuscript. The authors designed the study, reviewed every analysis and result, and take responsibility for the content.

### Author contributions (CRediT)

Rosalía Cayuela: conceptualization, methodology, formal analysis, investigation, writing – original draft. Clara Brunet Villarejo: data curation, investigation, validation, writing – review and editing. Petter Axcell Peñafiel Macías: software, data curation, validation, writing – review and editing. Ramsés Marrero García: conceptualization, methodology, software, supervision, project administration, writing – review and editing. All authors approved the final manuscript.

## Acknowledgements

We thank the authors of PRAM for a detailed article and supplementary material that made this reconstruction possible.

## Supplementary material

Cayuela R, Brunet Villarejo C, Peñafiel Macías PA, Marrero García R. Learned or fixed distance metrics for patient retrieval in ICU prediction models: a pre-registered factorial study reconciling discordant findings.

**Table S1.** TRIPOD+AI checklist. The study compares retrieval metrics for prediction models rather than developing one new model, so items on a single final model are answered for every compared arm. “Not applicable” marks items with no counterpart in this design.

| Topic | Where reported |
|---|---|
| Title | Title |
| Abstract | Abstract (structured) |
| Background and rationale | Introduction, paragraphs 1–3 |
| Objectives | Introduction, last paragraph |
| Data sources and dates | Methods: Data sources; Tier 2 (MIMIC-IV anchor years 2008–2019, eICU-CRD v2.0) |
| Setting and eligibility | Methods: Tier 1, Cohort and outcome; Tier 2, Cohort |
| Data preparation | Methods: Tier 1 inputs; Tier 2 plausibility ranges, imputation and standardisation |
| Outcome definition and timing | Methods: Tier 1 (hypotension within 6 h); Tier 2 (acute kidney injury and death within 168 h); Sensitivity analyses (KDIGO 48 h) |
| Predictors | Methods: Tier 1 inputs; Tier 2, PRAM’s 42 features; Table S2 |
| Sample size | Methods: Statistical analysis (all eligible patients; no calculation) |
| Missing data | Methods: Missing data (Tier 1); Tier 2 imputation; Table S2 (missingness by feature) |
| Analytical methods | Methods: learned metric, vote, Factors, Estimand, Statistical analysis |
| Class imbalance | Not applicable: no resampling or reweighting; prevalence enters the smoothed vote |
| Fairness | Not assessed; stated in Discussion: Strengths and limitations |
| Model output | Methods: predicted probabilities from the vote or the mixture |
| Training and evaluation data | Methods: Units (rotation and five folds); Tier 2 folds and bank |
| Ethical approval | Declarations: Ethics (HCB/2026/1429) |
| Funding | Declarations |
| Conflicts of interest | Declarations |
| Protocol and registration | Methods: Study design and registration (OSF 3SBFG, P5CA3) |
| Data sharing and code | Declarations: Data availability; Code availability |
| Patient and public involvement | Declarations |
| Participants (flow and characteristics) | Results: PRAM’s setting rebuilt; Table S2 |
| Model specification | Methods: equations for the metric and the vote; Factors table |
| Model performance | Results: Tables 1–4, Figure 1; Tables S3–S4 |
| Model updating | Not applicable |
| Interpretation | Discussion: Principal findings; Why the two results are complementary |
| Limitations | Discussion: Strengths and limitations |
| Usability and implications | Discussion: Implications |

**Table S2.** Tier 2 cohort: flow, outcomes and features. Counts are ICU stays. MIMIC-IV is the development database and eICU-CRD the target. Features are the minimum, maximum and last value in the first 24 h. Units: heart rate (hr) in beats/min, respiratory rate (rr) in breaths/min, SpO₂ in %, temperature in °C, blood pressure (sbp, dbp) in mmHg, weight in kg, blood urea nitrogen (bun), calcium and serum creatinine (scr) in mg/dL; gcs, Glasgow Coma Scale total. In eICU-CRD, weight is recorded once, so its three summaries coincide.

| **Flow** |  |  |  |  |
| Step | MIMIC-IV | eICU-CRD |  |  |
|---|---|---|---|---|
| First ICU stays | 65,366 | 139,367 |  |  |
| In anchor years 2008–2019 | 56,650 | — |  |  |
| Adults | 56,650 | 138,852 |  |  |
| ICU stay ≥ 24 h | 44,670 | 96,473 |  |  |
| Serum creatinine in first 24 h | 44,021 | 88,597 |  |  |
| **Outcome prevalence** |  |  |  |  |
| Outcome | MIMIC-IV | eICU-CRD |  |  |
| Acute kidney injury within 168 h | 28.3 % | 17.6 % |  |  |
| In-hospital death within 168 h | 6.0 % | 6.4 % |  |  |
| Acute kidney injury, KDIGO 48-h window (sensitivity) | 25.0 % | 15.5 % |  |  |
| **Features: missing (%) and median [IQR]** |  |  |  |  |
| Feature | MIMIC-IV missing (%) | MIMIC-IV median [IQR] | eICU-CRD missing (%) | eICU-CRD median [IQR] |
| age | 0.0 | 67.00 [55.00, 78.00] | 0.0 | 66.00 [54.00, 77.00] |
| sex_male | 0.0 | 1.00 [0.00, 1.00] | 0.0 | 1.00 [0.00, 1.00] |
| baseline_scr | 0.0 | 0.90 [0.70, 1.20] | 0.0 | 0.96 [0.71, 1.44] |
| hr_min | 0.2 | 69.00 [60.00, 79.00] | 1.3 | 68.00 [59.00, 79.00] |
| hr_max | 0.2 | 101.00 [89.00, 115.00] | 1.3 | 107.00 [94.00, 123.00] |
| hr_last | 0.2 | 82.00 [71.00, 95.00] | 1.3 | 83.00 [72.00, 96.00] |
| rr_min | 0.3 | 12.00 [10.00, 14.00] | 7.9 | 11.00 [8.00, 14.00] |
| rr_max | 0.3 | 27.00 [24.00, 31.00] | 7.9 | 30.00 [25.00, 37.00] |
| rr_last | 0.3 | 19.00 [16.00, 23.00] | 7.9 | 19.00 [16.00, 23.00] |
| spo2_min | 0.2 | 93.00 [91.00, 95.00] | 2.1 | 90.00 [84.00, 93.00] |
| spo2_max | 0.2 | 100.00 [99.00, 100.00] | 2.1 | 100.00 [100.00, 100.00] |
| spo2_last | 0.2 | 97.00 [95.00, 99.00] | 2.1 | 97.00 [95.00, 99.00] |
| temp_c_min | 3.5 | 36.44 [36.11, 36.67] | 88.3 | 35.90 [34.83, 36.60] |
| temp_c_max | 3.5 | 37.22 [36.94, 37.72] | 88.3 | 37.80 [37.30, 38.30] |
| temp_c_last | 3.5 | 36.89 [36.61, 37.22] | 88.3 | 37.20 [36.70, 37.70] |
| sbp_min | 0.5 | 91.00 [82.00, 101.00] | 1.3 | 85.00 [73.00, 100.00] |
| sbp_max | 0.5 | 146.00 [133.00, 162.00] | 1.3 | 157.00 [140.00, 177.00] |
| sbp_last | 0.5 | 117.00 [104.00, 132.00] | 1.3 | 120.00 [106.00, 137.00] |
| dbp_min | 0.5 | 46.00 [40.00, 53.00] | 1.3 | 44.00 [36.00, 52.00] |
| dbp_max | 0.5 | 86.00 [75.00, 99.00] | 1.3 | 95.00 [82.00, 112.00] |
| dbp_last | 0.5 | 62.00 [53.00, 72.00] | 1.3 | 63.00 [55.00, 74.00] |
| gcs_total_min | 0.2 | 11.00 [3.00, 15.00] | 3.6 | 14.00 [10.00, 15.00] |
| gcs_total_max | 0.2 | 15.00 [14.00, 15.00] | 3.6 | 15.00 [14.00, 15.00] |
| gcs_total_last | 0.2 | 15.00 [11.00, 15.00] | 3.6 | 15.00 [13.00, 15.00] |
| weight_kg_min | 0.5 | 78.50 [65.86, 93.12] | 1.9 | 80.20 [66.70, 97.10] |
| weight_kg_max | 0.5 | 80.40 [67.60, 96.00] | 1.9 | 80.20 [66.70, 97.10] |
| weight_kg_last | 0.5 | 79.92 [67.00, 95.30] | 1.9 | 80.20 [66.70, 97.10] |
| bun_min | 0.0 | 17.00 [12.00, 26.00] | 0.6 | 18.00 [12.00, 30.00] |
| bun_max | 0.0 | 19.00 [13.00, 30.00] | 0.6 | 19.00 [13.00, 32.00] |
| bun_last | 0.0 | 18.00 [12.00, 28.00] | 0.6 | 19.00 [12.00, 31.00] |
| calcium_min | 9.7 | 8.20 [7.70, 8.70] | 3.2 | 8.20 [7.70, 8.70] |
| calcium_max | 9.7 | 8.50 [8.00, 8.90] | 3.2 | 8.40 [7.90, 8.80] |
| calcium_last | 9.7 | 8.30 [7.90, 8.80] | 3.2 | 8.30 [7.80, 8.70] |
| inr_min | 14.1 | 1.20 [1.10, 1.40] | 59.5 | 1.20 [1.10, 1.50] |
| inr_max | 14.1 | 1.30 [1.10, 1.50] | 59.5 | 1.30 [1.10, 1.60] |
| inr_last | 14.1 | 1.20 [1.10, 1.40] | 59.5 | 1.23 [1.10, 1.50] |
| scr_feat_min | 0.0 | 0.90 [0.70, 1.20] | 0.0 | 0.96 [0.71, 1.44] |
| scr_feat_max | 0.0 | 1.00 [0.70, 1.40] | 0.0 | 1.01 [0.76, 1.58] |
| scr_feat_last | 0.0 | 0.90 [0.70, 1.30] | 0.0 | 0.99 [0.73, 1.50] |
| bun_cr_ratio_min | 0.0 | 17.27 [13.33, 22.50] | 0.6 | 17.14 [12.73, 23.08] |
| bun_cr_ratio_max | 0.0 | 20.00 [15.00, 25.45] | 0.6 | 18.33 [13.75, 24.56] |
| bun_cr_ratio_last | 0.0 | 18.18 [14.00, 23.75] | 0.6 | 17.72 [13.19, 23.81] |

**Table S3.** Every Tier 2 arm: discrimination and calibration. PRAM’s setting rebuilt (MIMIC-IV to eICU-CRD), k = 50. Full-matrix NCA is transferred from MIMIC-IV and fitted on the number of stays in brackets; “target bank” metrics are fitted on each fold’s eICU-CRD bank. CITL: calibration in the large. A slope is not estimable when the predictions are nearly constant within the outcome classes. AKI: acute kidney injury within 168 h.

| Outcome | Metric | Vote | Use | AUROC | Log-loss | CITL | Slope |
|---|---|---|---|---|---|---|---|
| AKI | Cosine | Smoothed count | Standalone | 0.7284 | 0.4148 | +0.094 | 1.055 |
| AKI | Cosine | Smoothed count | Mixture, logistic | 0.7666 | 0.3941 | −0.108 | 1.350 |
| AKI | Cosine | Smoothed count | Mixture, CatBoost | 0.7762 | 0.3878 | −0.200 | 1.133 |
| AKI | Cosine | Inverse distance | Standalone | 0.7291 | 0.4411 | +0.104 | 0.851 |
| AKI | Cosine | Inverse distance | Mixture, logistic | 0.7669 | 0.3930 | −0.122 | 1.287 |
| AKI | Cosine | Inverse distance | Mixture, CatBoost | 0.7762 | 0.3876 | −0.209 | 1.097 |
| AKI | Mutual information | Smoothed count | Standalone | 0.7371 | 0.4101 | +0.185 | 1.124 |
| AKI | Mutual information | Smoothed count | Mixture, logistic | 0.7679 | 0.3922 | −0.069 | 1.331 |
| AKI | Mutual information | Smoothed count | Mixture, CatBoost | 0.7757 | 0.3869 | −0.162 | 1.120 |
| AKI | Mutual information | Inverse distance | Standalone | 0.7379 | 0.4628 | +0.238 | 0.730 |
| AKI | Mutual information | Inverse distance | Mixture, logistic | 0.7681 | 0.3899 | −0.058 | 1.215 |
| AKI | Mutual information | Inverse distance | Mixture, CatBoost | 0.7758 | 0.3864 | −0.170 | 1.044 |
| AKI | Full-matrix NCA (5,000) | Smoothed count | Standalone | 0.7297 | 0.4147 | +0.181 | 1.152 |
| AKI | Full-matrix NCA (5,000) | Smoothed count | Mixture, logistic | 0.7650 | 0.3946 | −0.069 | 1.341 |
| AKI | Full-matrix NCA (5,000) | Smoothed count | Mixture, CatBoost | 0.7759 | 0.3876 | −0.161 | 1.145 |
| AKI | Full-matrix NCA (5,000) | Inverse distance | Standalone | 0.7305 | 0.4474 | +0.231 | 0.797 |
| AKI | Full-matrix NCA (5,000) | Inverse distance | Mixture, logistic | 0.7651 | 0.3925 | −0.069 | 1.226 |
| AKI | Full-matrix NCA (5,000) | Inverse distance | Mixture, CatBoost | 0.7760 | 0.3870 | −0.181 | 1.063 |
| AKI | Full-matrix NCA (2,000) | Smoothed count | Standalone | 0.7252 | 0.4169 | +0.166 | 1.147 |
| AKI | Full-matrix NCA (2,000) | Smoothed count | Mixture, logistic | 0.7623 | 0.3959 | −0.075 | 1.340 |
| AKI | Full-matrix NCA (2,000) | Smoothed count | Mixture, CatBoost | 0.7752 | 0.3882 | −0.182 | 1.133 |
| AKI | Full-matrix NCA (2,000) | Inverse distance | Standalone | 0.7259 | 0.4467 | +0.210 | 0.794 |
| AKI | Full-matrix NCA (2,000) | Inverse distance | Mixture, logistic | 0.7625 | 0.3938 | −0.086 | 1.221 |
| AKI | Full-matrix NCA (2,000) | Inverse distance | Mixture, CatBoost | 0.7753 | 0.3876 | −0.191 | 1.065 |
| AKI | Full-matrix NCA (10,000) | Smoothed count | Standalone | 0.7253 | 0.4163 | +0.217 | 1.115 |
| AKI | Full-matrix NCA (10,000) | Smoothed count | Mixture, logistic | 0.7632 | 0.3946 | −0.054 | 1.329 |
| AKI | Full-matrix NCA (10,000) | Smoothed count | Mixture, CatBoost | 0.7741 | 0.3879 | −0.174 | 1.107 |
| AKI | Full-matrix NCA (10,000) | Inverse distance | Standalone | 0.7261 | 0.4583 | +0.277 | 0.747 |
| AKI | Full-matrix NCA (10,000) | Inverse distance | Mixture, logistic | 0.7634 | 0.3925 | −0.063 | 1.210 |
| AKI | Full-matrix NCA (10,000) | Inverse distance | Mixture, CatBoost | 0.7742 | 0.3876 | −0.195 | 1.034 |
| AKI | Diagonal NCA | Smoothed count | Standalone | 0.7626 | 0.3893 | +0.159 | 1.083 |
| AKI | Diagonal NCA | Smoothed count | Mixture, logistic | 0.7727 | 0.3871 | −0.088 | 1.173 |
| AKI | Diagonal NCA | Smoothed count | Mixture, CatBoost | 0.7803 | 0.3801 | −0.117 | 1.117 |
| AKI | Diagonal NCA | Inverse distance | Standalone | 0.7634 | 0.4396 | +0.196 | 0.773 |
| AKI | Diagonal NCA | Inverse distance | Mixture, logistic | 0.7735 | 0.3853 | −0.080 | 1.079 |
| AKI | Diagonal NCA | Inverse distance | Mixture, CatBoost | 0.7805 | 0.3793 | −0.126 | 1.030 |
| AKI | Full-matrix NCA, target bank | Smoothed count | Standalone | 0.7209 | 0.4186 | +0.201 | 1.126 |
| AKI | Full-matrix NCA, target bank | Smoothed count | Mixture, logistic | 0.7631 | 0.3954 | −0.065 | 1.345 |
| AKI | Full-matrix NCA, target bank | Smoothed count | Mixture, CatBoost | 0.7750 | 0.3879 | −0.160 | 1.144 |
| AKI | Full-matrix NCA, target bank | Inverse distance | Standalone | 0.7214 | 0.4554 | +0.256 | 0.765 |
| AKI | Full-matrix NCA, target bank | Inverse distance | Mixture, logistic | 0.7632 | 0.3933 | −0.069 | 1.231 |
| AKI | Full-matrix NCA, target bank | Inverse distance | Mixture, CatBoost | 0.7750 | 0.3873 | −0.174 | 1.067 |
| AKI | Diagonal NCA, target bank | Smoothed count | Standalone | 0.7388 | 0.4093 | +0.169 | 1.083 |
| AKI | Diagonal NCA, target bank | Smoothed count | Mixture, logistic | 0.7722 | 0.3912 | −0.076 | 1.331 |
| AKI | Diagonal NCA, target bank | Smoothed count | Mixture, CatBoost | 0.7762 | 0.3866 | −0.163 | 1.119 |
| AKI | Diagonal NCA, target bank | Inverse distance | Standalone | 0.7400 | 0.4553 | +0.205 | 0.761 |
| AKI | Diagonal NCA, target bank | Inverse distance | Mixture, logistic | 0.7724 | 0.3892 | −0.076 | 1.239 |
| AKI | Diagonal NCA, target bank | Inverse distance | Mixture, CatBoost | 0.7763 | 0.3860 | −0.173 | 1.057 |
| AKI | Frozen base model | — | Logistic | 0.7445 | 0.4137 | −0.320 | 0.816 |
| AKI | Frozen base model | — | CatBoost | 0.7709 | 0.3953 | −0.375 | 0.899 |
| Mortality | Cosine | Smoothed count | Standalone | 0.8374 | 0.1873 | −0.025 | 1.087 |
| Mortality | Cosine | Smoothed count | Mixture, logistic | 0.8590 | 0.1804 | −0.024 | 1.207 |
| Mortality | Cosine | Smoothed count | Mixture, CatBoost | 0.8624 | 0.1781 | +0.049 | 1.043 |
| Mortality | Cosine | Inverse distance | Standalone | 0.8379 | 0.2524 | −0.030 | 0.604 |
| Mortality | Cosine | Inverse distance | Mixture, logistic | 0.8592 | 0.1797 | −0.026 | 1.171 |
| Mortality | Cosine | Inverse distance | Mixture, CatBoost | 0.8624 | 0.1780 | +0.051 | 0.998 |
| Mortality | Mutual information | Smoothed count | Standalone | 0.8397 | 0.1860 | +0.284 | 1.040 |
| Mortality | Mutual information | Smoothed count | Mixture, logistic | 0.8588 | 0.1799 | +0.106 | 1.168 |
| Mortality | Mutual information | Smoothed count | Mixture, CatBoost | 0.8637 | 0.1776 | +0.164 | 1.046 |
| Mortality | Mutual information | Inverse distance | Standalone | 0.8400 | 0.2986 | +0.317 | 0.408 |
| Mortality | Mutual information | Inverse distance | Mixture, logistic | 0.8589 | 0.1793 | +0.114 | 1.119 |
| Mortality | Mutual information | Inverse distance | Mixture, CatBoost | 0.8637 | 0.1775 | +0.170 | 0.990 |
| Mortality | Full-matrix NCA (5,000) | Smoothed count | Standalone | 0.8195 | 0.1955 | +0.360 | 1.249 |
| Mortality | Full-matrix NCA (5,000) | Smoothed count | Mixture, logistic | 0.8551 | 0.1828 | +0.103 | 1.216 |
| Mortality | Full-matrix NCA (5,000) | Smoothed count | Mixture, CatBoost | 0.8605 | 0.1799 | +0.161 | 1.038 |
| Mortality | Full-matrix NCA (5,000) | Inverse distance | Standalone | 0.8202 | 0.3331 | +0.470 | not estimable |
| Mortality | Full-matrix NCA (5,000) | Inverse distance | Mixture, logistic | 0.8552 | 0.1817 | +0.107 | 1.133 |
| Mortality | Full-matrix NCA (5,000) | Inverse distance | Mixture, CatBoost | 0.8606 | 0.1797 | +0.173 | 0.965 |
| Mortality | Full-matrix NCA (2,000) | Smoothed count | Standalone | 0.8133 | 0.1986 | +0.371 | 1.144 |
| Mortality | Full-matrix NCA (2,000) | Smoothed count | Mixture, logistic | 0.8557 | 0.1829 | +0.106 | 1.216 |
| Mortality | Full-matrix NCA (2,000) | Smoothed count | Mixture, CatBoost | 0.8595 | 0.1804 | +0.158 | 1.014 |
| Mortality | Full-matrix NCA (2,000) | Inverse distance | Standalone | 0.8138 | 0.3216 | +0.453 | not estimable |
| Mortality | Full-matrix NCA (2,000) | Inverse distance | Mixture, logistic | 0.8558 | 0.1819 | +0.104 | 1.148 |
| Mortality | Full-matrix NCA (2,000) | Inverse distance | Mixture, CatBoost | 0.8596 | 0.1803 | +0.161 | 0.955 |
| Mortality | Full-matrix NCA (10,000) | Smoothed count | Standalone | 0.8090 | 0.2001 | +0.410 | 1.265 |
| Mortality | Full-matrix NCA (10,000) | Smoothed count | Mixture, logistic | 0.8540 | 0.1835 | +0.119 | 1.230 |
| Mortality | Full-matrix NCA (10,000) | Smoothed count | Mixture, CatBoost | 0.8597 | 0.1805 | +0.177 | 1.052 |
| Mortality | Full-matrix NCA (10,000) | Inverse distance | Standalone | 0.8094 | 0.3362 | +0.535 | not estimable |
| Mortality | Full-matrix NCA (10,000) | Inverse distance | Mixture, logistic | 0.8541 | 0.1823 | +0.123 | 1.146 |
| Mortality | Full-matrix NCA (10,000) | Inverse distance | Mixture, CatBoost | 0.8598 | 0.1801 | +0.187 | 0.974 |
| Mortality | Diagonal NCA | Smoothed count | Standalone | 0.8349 | 0.1872 | +0.265 | 1.108 |
| Mortality | Diagonal NCA | Smoothed count | Mixture, logistic | 0.8569 | 0.1809 | +0.097 | 1.179 |
| Mortality | Diagonal NCA | Smoothed count | Mixture, CatBoost | 0.8631 | 0.1780 | +0.155 | 1.068 |
| Mortality | Diagonal NCA | Inverse distance | Standalone | 0.8355 | 0.3198 | +0.325 | 0.363 |
| Mortality | Diagonal NCA | Inverse distance | Mixture, logistic | 0.8571 | 0.1800 | +0.103 | 1.099 |
| Mortality | Diagonal NCA | Inverse distance | Mixture, CatBoost | 0.8633 | 0.1777 | +0.170 | 0.981 |
| Mortality | Full-matrix NCA, target bank | Smoothed count | Standalone | 0.8191 | 0.1958 | +0.398 | 1.163 |
| Mortality | Full-matrix NCA, target bank | Smoothed count | Mixture, logistic | 0.8555 | 0.1825 | +0.126 | 1.214 |
| Mortality | Full-matrix NCA, target bank | Smoothed count | Mixture, CatBoost | 0.8611 | 0.1796 | +0.183 | 1.052 |
| Mortality | Full-matrix NCA, target bank | Inverse distance | Standalone | 0.8194 | 0.3333 | +0.487 | 0.328 |
| Mortality | Full-matrix NCA, target bank | Inverse distance | Mixture, logistic | 0.8557 | 0.1815 | +0.126 | 1.142 |
| Mortality | Full-matrix NCA, target bank | Inverse distance | Mixture, CatBoost | 0.8613 | 0.1792 | +0.192 | 0.987 |
| Mortality | Diagonal NCA, target bank | Smoothed count | Standalone | 0.8392 | 0.1847 | +0.214 | 1.039 |
| Mortality | Diagonal NCA, target bank | Smoothed count | Mixture, logistic | 0.8581 | 0.1797 | +0.078 | 1.159 |
| Mortality | Diagonal NCA, target bank | Smoothed count | Mixture, CatBoost | 0.8643 | 0.1769 | +0.136 | 1.054 |
| Mortality | Diagonal NCA, target bank | Inverse distance | Standalone | 0.8403 | 0.3046 | +0.246 | 0.400 |
| Mortality | Diagonal NCA, target bank | Inverse distance | Mixture, logistic | 0.8583 | 0.1790 | +0.083 | 1.098 |
| Mortality | Diagonal NCA, target bank | Inverse distance | Mixture, CatBoost | 0.8647 | 0.1766 | +0.146 | 0.990 |
| Mortality | Frozen base model | — | Logistic | 0.8477 | 0.1849 | −0.025 | 1.021 |
| Mortality | Frozen base model | — | CatBoost | 0.8564 | 0.1827 | +0.088 | 0.860 |

**Table S4.** Every Tier 2 cell of the factorial design and the sensitivity analyses. Δ AUROC is the metric’s AUROC minus cosine’s, with the same vote and use; 95 % CIs from 2,000 stay resamples shared by all arms. Verdicts follow the pre-registered rule: “metric better” when the lower limit is above 0, “cosine better” when the upper limit is below 0. U, use; V, vote; I, NCA implementation. AKI: acute kidney injury within 168 h.

| **A. Every cell** |  |  |  |  |  |
| Outcome | Metric | Vote | Use | Δ AUROC (95 % CI) | Verdict |
|---|---|---|---|---|---|
| AKI | Mutual information | Smoothed count | Standalone | +0.0088 (+0.0057 to +0.0118) | Metric better |
| AKI | Mutual information | Smoothed count | Mixture, logistic | +0.0013 (−0.0003 to +0.0028) | No difference shown |
| AKI | Mutual information | Smoothed count | Mixture, CatBoost | −0.0006 (−0.0014 to +0.0003) | No difference shown |
| AKI | Mutual information | Inverse distance | Standalone | +0.0088 (+0.0058 to +0.0117) | Metric better |
| AKI | Mutual information | Inverse distance | Mixture, logistic | +0.0012 (−0.0004 to +0.0028) | No difference shown |
| AKI | Mutual information | Inverse distance | Mixture, CatBoost | −0.0005 (−0.0014 to +0.0004) | No difference shown |
| AKI | Full-matrix NCA (5,000) | Smoothed count | Standalone | +0.0014 (−0.0016 to +0.0044) | No difference shown |
| AKI | Full-matrix NCA (5,000) | Smoothed count | Mixture, logistic | −0.0017 (−0.0032 to −0.0001) | Cosine better |
| AKI | Full-matrix NCA (5,000) | Smoothed count | Mixture, CatBoost | −0.0003 (−0.0011 to +0.0006) | No difference shown |
| AKI | Full-matrix NCA (5,000) | Inverse distance | Standalone | +0.0014 (−0.0015 to +0.0043) | No difference shown |
| AKI | Full-matrix NCA (5,000) | Inverse distance | Mixture, logistic | −0.0018 (−0.0033 to −0.0003) | Cosine better |
| AKI | Full-matrix NCA (5,000) | Inverse distance | Mixture, CatBoost | −0.0003 (−0.0011 to +0.0006) | No difference shown |
| AKI | Full-matrix NCA (2,000) | Smoothed count | Standalone | −0.0032 (−0.0061 to −0.0000) | Cosine better |
| AKI | Full-matrix NCA (2,000) | Smoothed count | Mixture, logistic | −0.0043 (−0.0058 to −0.0027) | Cosine better |
| AKI | Full-matrix NCA (2,000) | Smoothed count | Mixture, CatBoost | −0.0011 (−0.0019 to −0.0002) | Cosine better |
| AKI | Full-matrix NCA (2,000) | Inverse distance | Standalone | −0.0032 (−0.0061 to −0.0001) | Cosine better |
| AKI | Full-matrix NCA (2,000) | Inverse distance | Mixture, logistic | −0.0044 (−0.0059 to −0.0029) | Cosine better |
| AKI | Full-matrix NCA (2,000) | Inverse distance | Mixture, CatBoost | −0.0010 (−0.0018 to −0.0001) | Cosine better |
| AKI | Full-matrix NCA (10,000) | Smoothed count | Standalone | −0.0031 (−0.0060 to +0.0000) | No difference shown |
| AKI | Full-matrix NCA (10,000) | Smoothed count | Mixture, logistic | −0.0034 (−0.0049 to −0.0019) | Cosine better |
| AKI | Full-matrix NCA (10,000) | Smoothed count | Mixture, CatBoost | −0.0021 (−0.0030 to −0.0013) | Cosine better |
| AKI | Full-matrix NCA (10,000) | Inverse distance | Standalone | −0.0030 (−0.0059 to +0.0001) | No difference shown |
| AKI | Full-matrix NCA (10,000) | Inverse distance | Mixture, logistic | −0.0035 (−0.0049 to −0.0020) | Cosine better |
| AKI | Full-matrix NCA (10,000) | Inverse distance | Mixture, CatBoost | −0.0021 (−0.0029 to −0.0013) | Cosine better |
| AKI | Diagonal NCA | Smoothed count | Standalone | +0.0342 (+0.0303 to +0.0382) | Metric better |
| AKI | Diagonal NCA | Smoothed count | Mixture, logistic | +0.0061 (+0.0040 to +0.0082) | Metric better |
| AKI | Diagonal NCA | Smoothed count | Mixture, CatBoost | +0.0041 (+0.0027 to +0.0055) | Metric better |
| AKI | Diagonal NCA | Inverse distance | Standalone | +0.0343 (+0.0303 to +0.0383) | Metric better |
| AKI | Diagonal NCA | Inverse distance | Mixture, logistic | +0.0066 (+0.0044 to +0.0087) | Metric better |
| AKI | Diagonal NCA | Inverse distance | Mixture, CatBoost | +0.0042 (+0.0028 to +0.0056) | Metric better |
| AKI | Full-matrix NCA, target bank | Smoothed count | Standalone | −0.0075 (−0.0105 to −0.0044) | Cosine better |
| AKI | Full-matrix NCA, target bank | Smoothed count | Mixture, logistic | −0.0036 (−0.0051 to −0.0020) | Cosine better |
| AKI | Full-matrix NCA, target bank | Smoothed count | Mixture, CatBoost | −0.0012 (−0.0021 to −0.0003) | Cosine better |
| AKI | Full-matrix NCA, target bank | Inverse distance | Standalone | −0.0078 (−0.0108 to −0.0047) | Cosine better |
| AKI | Full-matrix NCA, target bank | Inverse distance | Mixture, logistic | −0.0037 (−0.0053 to −0.0022) | Cosine better |
| AKI | Full-matrix NCA, target bank | Inverse distance | Mixture, CatBoost | −0.0012 (−0.0021 to −0.0004) | Cosine better |
| AKI | Diagonal NCA, target bank | Smoothed count | Standalone | +0.0105 (+0.0068 to +0.0141) | Metric better |
| AKI | Diagonal NCA, target bank | Smoothed count | Mixture, logistic | +0.0056 (+0.0034 to +0.0076) | Metric better |
| AKI | Diagonal NCA, target bank | Smoothed count | Mixture, CatBoost | −0.0001 (−0.0012 to +0.0010) | No difference shown |
| AKI | Diagonal NCA, target bank | Inverse distance | Standalone | +0.0109 (+0.0072 to +0.0145) | Metric better |
| AKI | Diagonal NCA, target bank | Inverse distance | Mixture, logistic | +0.0055 (+0.0034 to +0.0076) | Metric better |
| AKI | Diagonal NCA, target bank | Inverse distance | Mixture, CatBoost | +0.0000 (−0.0011 to +0.0011) | No difference shown |
| Mortality | Mutual information | Smoothed count | Standalone | +0.0023 (−0.0012 to +0.0059) | No difference shown |
| Mortality | Mutual information | Smoothed count | Mixture, logistic | −0.0001 (−0.0016 to +0.0014) | No difference shown |
| Mortality | Mutual information | Smoothed count | Mixture, CatBoost | +0.0013 (+0.0000 to +0.0026) | Metric better |
| Mortality | Mutual information | Inverse distance | Standalone | +0.0020 (−0.0013 to +0.0056) | No difference shown |
| Mortality | Mutual information | Inverse distance | Mixture, logistic | −0.0003 (−0.0018 to +0.0012) | No difference shown |
| Mortality | Mutual information | Inverse distance | Mixture, CatBoost | +0.0012 (+0.0001 to +0.0025) | Metric better |
| Mortality | Full-matrix NCA (5,000) | Smoothed count | Standalone | −0.0179 (−0.0223 to −0.0136) | Cosine better |
| Mortality | Full-matrix NCA (5,000) | Smoothed count | Mixture, logistic | −0.0039 (−0.0055 to −0.0022) | Cosine better |
| Mortality | Full-matrix NCA (5,000) | Smoothed count | Mixture, CatBoost | −0.0019 (−0.0032 to −0.0006) | Cosine better |
| Mortality | Full-matrix NCA (5,000) | Inverse distance | Standalone | −0.0177 (−0.0220 to −0.0136) | Cosine better |
| Mortality | Full-matrix NCA (5,000) | Inverse distance | Mixture, logistic | −0.0041 (−0.0057 to −0.0024) | Cosine better |
| Mortality | Full-matrix NCA (5,000) | Inverse distance | Mixture, CatBoost | −0.0019 (−0.0032 to −0.0006) | Cosine better |
| Mortality | Full-matrix NCA (2,000) | Smoothed count | Standalone | −0.0241 (−0.0286 to −0.0197) | Cosine better |
| Mortality | Full-matrix NCA (2,000) | Smoothed count | Mixture, logistic | −0.0033 (−0.0049 to −0.0016) | Cosine better |
| Mortality | Full-matrix NCA (2,000) | Smoothed count | Mixture, CatBoost | −0.0029 (−0.0041 to −0.0016) | Cosine better |
| Mortality | Full-matrix NCA (2,000) | Inverse distance | Standalone | −0.0241 (−0.0286 to −0.0199) | Cosine better |
| Mortality | Full-matrix NCA (2,000) | Inverse distance | Mixture, logistic | −0.0035 (−0.0051 to −0.0018) | Cosine better |
| Mortality | Full-matrix NCA (2,000) | Inverse distance | Mixture, CatBoost | −0.0029 (−0.0041 to −0.0017) | Cosine better |
| Mortality | Full-matrix NCA (10,000) | Smoothed count | Standalone | −0.0284 (−0.0328 to −0.0239) | Cosine better |
| Mortality | Full-matrix NCA (10,000) | Smoothed count | Mixture, logistic | −0.0050 (−0.0065 to −0.0034) | Cosine better |
| Mortality | Full-matrix NCA (10,000) | Smoothed count | Mixture, CatBoost | −0.0027 (−0.0039 to −0.0015) | Cosine better |
| Mortality | Full-matrix NCA (10,000) | Inverse distance | Standalone | −0.0285 (−0.0329 to −0.0241) | Cosine better |
| Mortality | Full-matrix NCA (10,000) | Inverse distance | Mixture, logistic | −0.0051 (−0.0066 to −0.0036) | Cosine better |
| Mortality | Full-matrix NCA (10,000) | Inverse distance | Mixture, CatBoost | −0.0026 (−0.0038 to −0.0015) | Cosine better |
| Mortality | Diagonal NCA | Smoothed count | Standalone | −0.0025 (−0.0070 to +0.0020) | No difference shown |
| Mortality | Diagonal NCA | Smoothed count | Mixture, logistic | −0.0021 (−0.0041 to −0.0002) | Cosine better |
| Mortality | Diagonal NCA | Smoothed count | Mixture, CatBoost | +0.0007 (−0.0009 to +0.0023) | No difference shown |
| Mortality | Diagonal NCA | Inverse distance | Standalone | −0.0025 (−0.0069 to +0.0019) | No difference shown |
| Mortality | Diagonal NCA | Inverse distance | Mixture, logistic | −0.0022 (−0.0041 to −0.0003) | Cosine better |
| Mortality | Diagonal NCA | Inverse distance | Mixture, CatBoost | +0.0009 (−0.0007 to +0.0025) | No difference shown |
| Mortality | Full-matrix NCA, target bank | Smoothed count | Standalone | −0.0183 (−0.0225 to −0.0138) | Cosine better |
| Mortality | Full-matrix NCA, target bank | Smoothed count | Mixture, logistic | −0.0035 (−0.0051 to −0.0019) | Cosine better |
| Mortality | Full-matrix NCA, target bank | Smoothed count | Mixture, CatBoost | −0.0013 (−0.0026 to +0.0000) | No difference shown |
| Mortality | Full-matrix NCA, target bank | Inverse distance | Standalone | −0.0186 (−0.0227 to −0.0143) | Cosine better |
| Mortality | Full-matrix NCA, target bank | Inverse distance | Mixture, logistic | −0.0036 (−0.0051 to −0.0020) | Cosine better |
| Mortality | Full-matrix NCA, target bank | Inverse distance | Mixture, CatBoost | −0.0012 (−0.0024 to +0.0001) | No difference shown |
| Mortality | Diagonal NCA, target bank | Smoothed count | Standalone | +0.0018 (−0.0024 to +0.0062) | No difference shown |
| Mortality | Diagonal NCA, target bank | Smoothed count | Mixture, logistic | −0.0008 (−0.0027 to +0.0009) | No difference shown |
| Mortality | Diagonal NCA, target bank | Smoothed count | Mixture, CatBoost | +0.0019 (+0.0005 to +0.0034) | Metric better |
| Mortality | Diagonal NCA, target bank | Inverse distance | Standalone | +0.0023 (−0.0019 to +0.0067) | No difference shown |
| Mortality | Diagonal NCA, target bank | Inverse distance | Mixture, logistic | −0.0009 (−0.0027 to +0.0009) | No difference shown |
| Mortality | Diagonal NCA, target bank | Inverse distance | Mixture, CatBoost | +0.0022 (+0.0008 to +0.0037) | Metric better |
| **B. Attribution: switches from Tier 2’s home levels** |  |  |  |  |  |
| Home levels: mixture with the frozen logistic model, inverse-distance vote, full-matrix NCA transferred. Home Δ: AKI −0.0018 (−0.0033 to −0.0003); mortality −0.0041 (−0.0057 to −0.0024); cosine better in both. |  |  |  |  |  |
| Outcome | Factors switched to PERISIM’s level | Δ AUROC after switch (95 % CI) | Verdict | Sufficient |  |
| AKI | U | +0.0014 (−0.0015 to +0.0043) | No difference shown | Yes |  |
| AKI | V | −0.0017 (−0.0032 to −0.0001) | Cosine better | No |  |
| AKI | I | +0.0066 (+0.0044 to +0.0087) | Metric better | Yes |  |
| AKI | U + V | +0.0014 (−0.0016 to +0.0044) | No difference shown | Yes |  |
| AKI | U + I | +0.0343 (+0.0303 to +0.0383) | Metric better | Yes |  |
| AKI | V + I | +0.0061 (+0.0040 to +0.0082) | Metric better | Yes |  |
| AKI | U + V + I | +0.0342 (+0.0303 to +0.0382) | Metric better | Yes |  |
| Mortality | U | −0.0177 (−0.0220 to −0.0136) | Cosine better | No |  |
| Mortality | V | −0.0039 (−0.0055 to −0.0022) | Cosine better | No |  |
| Mortality | I | −0.0022 (−0.0041 to −0.0003) | Cosine better | No |  |
| Mortality | U + V | −0.0179 (−0.0223 to −0.0136) | Cosine better | No |  |
| Mortality | U + I | −0.0025 (−0.0069 to +0.0019) | No difference shown | Yes |  |
| Mortality | V + I | −0.0021 (−0.0041 to −0.0002) | Cosine better | No |  |
| Mortality | U + V + I | −0.0025 (−0.0070 to +0.0020) | No difference shown | Yes |  |
| **C. Sensitivity analyses** |  |  |  |  |  |
| Analysis | Cell | Δ AUROC (95 % CI) | Verdict |  |  |
| AKI, KDIGO 48-h window (prevalence 15.5 %) | Home levels | −0.0019 (−0.0034 to −0.0003) | Cosine better |  |  |
| AKI, KDIGO 48-h window | Switch U | −0.0008 (−0.0039 to +0.0024) | No difference shown |  |  |
| AKI, KDIGO 48-h window | Switch V | −0.0017 (−0.0033 to −0.0000) | Cosine better |  |  |
| AKI, KDIGO 48-h window | Switch I | +0.0078 (+0.0053 to +0.0100) | Metric better |  |  |
| AKI, KDIGO 48-h window | Switch U + V | −0.0006 (−0.0039 to +0.0026) | No difference shown |  |  |
| AKI, KDIGO 48-h window | Switch U + I | +0.0387 (+0.0343 to +0.0429) | Metric better |  |  |
| AKI, KDIGO 48-h window | Switch V + I | +0.0074 (+0.0051 to +0.0096) | Metric better |  |  |
| AKI, KDIGO 48-h window | Switch U + V + I | +0.0383 (+0.0339 to +0.0425) | Metric better |  |  |
| Mixing weight chosen by log-loss, AKI | Home levels | −0.0017 (−0.0031 to −0.0002) | Cosine better |  |  |
| Mixing weight chosen by log-loss, AKI | Switch U | +0.0014 (−0.0015 to +0.0043) | No difference shown |  |  |
| Mixing weight chosen by log-loss, mortality | Home levels | −0.0037 (−0.0055 to −0.0019) | Cosine better |  |  |
| Mixing weight chosen by log-loss, mortality | Switch U | −0.0177 (−0.0220 to −0.0137) | Cosine better |  |  |

The KDIGO 48-h analysis used the frozen logistic model’s AUROC of 0.746; the cosine mixture gained +0.0225 (+0.0201 to +0.0248) over it.

